# Feasibility of a Paired Home – Early Learning Center Silicone Wristband Exposure Protocol Among Preschool Children: Results of the TEACH Pilot Study

**DOI:** 10.64898/2026.12.14.26369723

**Authors:** Raul Ruiz-Perez, Lauren E. Beagle, Yue Pan, Angelina Andrew, Linda McCauley, Anne Fitzpatrick, Abby D. Mutic

**Author notes:** **Corresponding author:** Dr. Abby Mutic Nell Hodgson Woodruff School of Nursing, Emory University 1520 Clifton Road NE, Atlanta, GA 30322, USA.

## Abstract

**Background:** Young children spend over 90% of their time indoors, yet early child education (ECE) centers remain highly understudied for environmental chemical exposures. Preschool children have unique physical and behavioral characteristics and little control over their environments, making them particularly vulnerable to indoor pollutants. These exposures can contribute to respiratory disease and other negative health outcomes. This study evaluated the feasibility and tolerability of a paired home–ECE silicone wristband protocol among preschool children, integrated with classroom indoor air quality (IAQ) monitoring, urine collection, and caregiver surveys.

**Methods:** 44 preschool children (ages 3–5 years old) were enrolled across two Georgia ECEs (suburban and urban) during two spring months. Children wore silicone wristbands, exchanged between school and home, for 3 consecutive days and provided a spot urine sample. IAQ monitors assessed four classrooms over 9-12 school days. Feasibility measures included ease of protocols, acceptability of measurements, and research participation.

**Results:** Of 46 consented children, 44 began the protocol: 40 (91%) completed all protocol components, 41 (93%) provided a spot urine, and 32 (73%) returned every wristband (77 of 91 bands, 85%). IAQ measurements showed high variability during weekday school hours: CO_2_ averaged 821 ppm (range: 400–2,029; 32% of readings at or above 1,000 ppm), TVOC averaged 285 ppb (range: 46–2,952; peaking midday), and PM2.5 averaged 13 μg/m^3^ (range: 1-73). Among 47 caregiver and staff respondents, 77% reported wristbands stayed on without difficulty, 87% agreed they did not interfere with learning or play, 68% were eager to participate, and 77% expressed willingness for future research.

**Conclusion:** Silicone wristbands and IAQ monitors are practical and acceptable tools for environmental exposure monitoring in ECE settings. These findings demonstrate that ECE sites can successfully support rigorous environmental health research, laying out the groundwork for future studies to expand chemical analysis and develop targeted interventions reducing indoor exposures. As ECEs serve predominantly low-income communities facing disproportionate environmental health burdens, this work is critical to support healthy school environments where children can thrive and learn.

## Background

Air pollution is an increasing threat to human health worldwide, yet despite this concern less is known about indoor air quality and its effects on vulnerable populations such as children. Specifically, young children spend 80 to 90% of their time indoors and are therefore frequently exposed to pollutants in indoor air,^1-3^ and many of those attending center-based care spend most of their weekday hours in early child education (ECE) centers. Indoor air quality (IAQ), in these environments has been associated with children’s respiratory health and increasingly with cognitive and learning outcomes. Ventilation deficits and elevated carbon dioxide have been linked to reduced attention and diminished performance on cognitive tasks in the classroom. ECE centers function simultaneously as living and learning environments. The quality of the air children breathe in these settings may directly affect both their health and early cognitive development. Compared to adults, children are especially susceptible to environmental exposures as they inhale, ingest, and absorb more air water and food per unit of body weight,^4^ and have frequent hand to mouth behaviors that increase nondietary ingestion of chemicals from surfaces and objects and dust.^5^ All in all, preschool aged children have little agency over their surroundings and cannot identify or avoid exposures themselves, placing responsibility for a health environment on the adults and institutions that care for them.

A range of pollutants and chemicals of concern have been documented in ECE and childcare environments as shown by a national and state survey of licenses centers with reported detectable volatile organic compounds (VOCs), as well as pesticides, allergens, and lead.^6,7^ Smaller studies have measured volatile organic compounds (VOC) and particulate matter (PM) in childcare facilities.^8,9^ Additional environmental sources common to these settings include the frequent use of cleaning and disinfection products, that have been associated with chemical exposures relevant to children’s health.^8,9^ Carbon dioxide, particulate matter, and total VOCs further reflect the combined influence of ventilation, occupancy, and commercial product use across the school day. These pollutants are directly relevant to respiratory health as particulate matter (indoor environment) nitrogen dioxide and other allergens have been associated with asthma morbidity in children^10^ and among preschool aged children with asthma, where a study has reported that each 10-microgram increase in home-based particulate matter was associated with more frequent symptoms at night, wheezing, and rescue medication usage.^11^

ECE educators and staff play a critical role in understanding and reducing exposures occurring in the indoor microenvironment. ECE educators and staff are often members of the communities they serve and are familiar with potential neighborhood exposures as well as the chemical products used in the ECE, making them key stakeholders in future intervention work. Beyond assisting with exposure monitoring among children, their buy-in is essential for broader acceptance of and participation in research.

Capturing the complexity of the environments that occur in homes and childcare facilities requires a multi-measure approach. For this feasibility study, we integrated silicone wristbands as a noninvasive record of children’s personal chemical exposures as they move between home and school.^12-14^ In addition to silicone wristbands paired with classroom IAQ monitoring, caregiver surveys added socio-behavioral information to complement objective exposure/biological markers. Together, these measures captured complementary exposure pathways, yielding a more complete picture to guide future work. Despite growing knowledge of these exposures, no established, validated multi-measure protocol exists for simultaneously collecting IAQ and chemical exposure data across children, ECE staff, and caregivers in an ECE setting. Previous research has investigated exposure to cleaning products and disinfectants in ECEs^15^ and the feasibility of assessing children’s exposure to air pollution.^16^ However, the feasibility of integrating multiple exposure assessment methods in U.S. ECE settings remains understudied. Studies including younger children have relied on single exposure tools without paired IAQ monitoring, biomonitoring, or coupled caregiver measures,^12^ have been conducted only in the home environment,^17^ or have not differentiated wristbands use between the home and school environment.^18^ The practical feasibility of combining these methods in real ECE classrooms with preschool aged participants remained understudied. ECE settings also differ from K-12 schools because preschool children spend long days in a single classroom, nap on floor mats, and play close to the floor and are often converted or aging buildings with high occupant density and frequent cleaning and disinfection.^8,19^

The primary aim of this study was to evaluate the feasibility of a paired home-ECE silicone wristband protocol among preschool children. Secondary aims were to assess whether the protocol could be integrated with continuous classroom IAQ monitoring, spot urine collection, and caregiver and staff surveys to inform the design of future interventions supporting healthy environments for early learning.

## Methods

### Study Design and Setting

This feasibility study reports pilot data collected in 2023 at two Sheltering Arms early learning centers in Atlanta, Georgia (urban and suburban ECEs). Sheltering Arms (established in 1888) is a private early education provider that serves infants through preschool-aged children and offers family support services such as GED courses, job search, and housing assistance through 11 centers. Full design, recruitment, sampling, and laboratory detail have been reported previously.^20^ Briefly, a convenience sample, based on what the two centers could support within the study timeframe, included preschool-aged children (3 to 5 years old) who attended an ECE center for at least 30 days and ECE teachers and staff were enrolled and followed for 3 consecutive days. Children with chronic hepatic or renal disease, and children with a primary language other than English or Spanish, were excluded. Personal chemical exposures were assessed using paired silicone wristbands, continuously worn and exchanged between the ECE and home settings across three consecutive days and nights.^21^ Main study variables are described below, followed by eight feasibility indicators. All instruments were completed on paper and entered weekly into REDCap^21^ by trained research assistants.

### Study Measures

#### Indoor air quality (IAQ)

Airthings View Plus monitors (Airthings, AS, Oslo, Norway) recorded IAQ continuously in four classrooms, two at each site, 14 (urban) and 28 (suburban) calendar days, with suburban monitoring interrupted from March 31 to April 10. Readings were recorded every 2.5 or 5 minutes and uploaded to the Airthings cloud platform. Monitors were placed at breathing zone height, out of children’s reach, and away from doors, windows, vents, and heat sources. Each monitor measures carbon dioxide (CO_2_), total volatile organic compounds (TVOC), fine particulate matter (PM_1.0_ and PM_2.5_), radon, temperature, humidity, and noise. This paper summarizes CO_2_ in parts per million (ppm), TVOC in parts per billion (ppb), PM_1.0_ and PM_2.5_ in micrograms per cubic meter (µg/m^3^). Device setup procedures are detailed elsewhere.^20^

#### Spot urine collection

A single spot urine sample (10-30 mL) was collected from each child on day 1 with the help of a caregiver, ECE staff, or research team member, based on caregiver/child preference. Labeled samples were placed on ice and transported to the Emory University LEADER laboratory where they were aliquoted and stored at -20°C until analysis.

#### Personal passive sampling

Noninvasive silicone wristbands passively absorb chemicals from the air and provide a record of personal exposure. Each child exchanged a labeled home and ECE wristband for three consecutive days. The ECE band was worn during the school day (∼7 hours) and the home wristband was worn while outside the ECE and overnight (∼17hrs). Caregivers, ECE staff, and research assistants helped with daily exchanges and storage in sealed bags held onsite. Enrolled ECE staff followed the same procedures for first-hand experience. Upon final wristband removal, bands were again stored in their sealed bag, transported to the LEADER laboratory, and stored at -20°C. Untargeted chemical analysis was performed by gas chromatography high-resolution mass spectrometry (GC-HRMS). Results for the chemical analysis are reported separately.

#### Child respiratory health

Caregivers completed a Health Questionnaire once during the study period. It included CHILDhood Asthma Risk Tool (CHART), a symptom-based screener for preschool asthma risk.^22^ CHART uses caregiver reported wheeze and cough episodes, medication use, and health care use in the prior 12 months to classify children as low, moderate, or high risk of developing asthma. The Home Environment Questionnaire collected additional child health information such as current medical conditions, medications, sleep patterns, dietary habits, presence of household tobacco and/or marijuana use, and family medical history,

#### Home and ECE environmental practices

The Home Environment Questionnaire was completed by child caregivers, and the ECE Facility Questionnaire was completed by ECE directors and teachers. Practices that can shape indoor exposures were collected such as personal care, cleaning, and pesticide product use and frequency, recent construction, remodeling, building damage, flooring, heating, cooling, and ventilation practices. Data also included staff to child ratios, children’s time in classroom and other areas of the ECE, eating practices, and air filtration. The home version asked about similar items with additional household characteristics such as household size, shared rooms, income, education, race/ethnicity, marital status, insurance, and housing history and length of time in locations.

#### Feasibility Questionnaire

At the end of the study (day 3), caregivers and ECE staff completed a 12-item Feasibility Questionnaire. Items were rated on a 7-point scale from strongly disagree (1) to strongly agree (7), with an option for cannot say or no reply (9). Three items asked about concerns for environmental exposures and beliefs that exposures affect children’s learning and behavior. Nine items addressed participant willingness for research, wristband retention, disruptions with learning or play, wristband sizing, assistance with wristband exchange, ease of urine collection, and study timeline.

### Feasibility metric definitions

Feasibility was operationalized with eight indicators in accordance to Thabane’s Typology of a pilot study outcomes^23^ and guidance for conduction of feasibility studies^.24^ Unless otherwise noted, rates are reported overall and by ECE site (urban, suburban).

a. Reach. The proportion of all children aged 3 to 5 years at the two centers whose families consented.
b. Enrollment rate. The proportion of recruited participants who were formally enrolled and began the study.
c. Wristband wear duration. The distribution of children for wear days 3-0
d. Wristband loss rate by microenvironment. The proportion of wristbands not returned.
e. Urine sample collection rate
f. Environmental monitoring data completeness
g. Survey completion
h. ECE staff voluntary wristband participation

### Statistical Analysis

Descriptive statistics summarize feasibility outcomes, consistent with the exploratory purpose of this pilot. Frequencies and percentages characterized by categorical feasibility indicators (recruitment, enrollment, wristband wear duration and loss, sample collection, and survey completion) are reported overall and by site, with Wilson 95% confidence intervals (CIs). Because each child contributed two or more bands, CIs for band-level rates were obtained by bootstrap resampling of children (2,000 replicates). Rates for children were based on the 44 children who began the protocol. For each feasibility questionnaire item, we report the percentage of respondents who agreed or strongly agreed (6 or 7 on the 7-point scale), counting each adult once, with Wilson 95% CIs. Continuous IAQ measures (CO_2_, TVOC, PM_2.5_) were summarized for weekday school hours (7:00 am to 5:00 pm), weekday night and weekends, with each classroom weighted equally, using means, ranges, and the proportion of readings in each AirThings reference level. School-hour readings for each classroom are also shown as medians and interquartile ranges, because the readings are right-skewed. Between-classroom variation was estimated from daily school-hour means with a random-intercept model on the log scale and reported as the share of variance between classrooms, with a 95% CI from a parametric bootstrap. No hypothesis tests were performed. Statistical analysis was performed using R version 4.4.1 and 4.6.0.

## Results

Of the approximately 189 children aged 3 to 5 years who attended the two centers, 46 (24.3%) consented to take part (reach; urban 23/120, 19.2%; suburban 23/69, 33.3%; Figure 1; Table 2). Two children (4.3%; one per site) withdrew before the study started, and the remaining 44 (95.7%) began the study protocol on day 1. No child withdrew after the protocol began, and 40/44 (90.9%; 95% CI 78.8-96.4) completed all protocol components (wristband wear, spot urine sample, and caregiver questionnaire; urban 18/22, suburban 22/22). All 44 children (100%) completed at least one wristband wear day, and 27 (61.4%; 95% CI 46.6-74.3) had complete wristband data on all 3 days. Complete 3-day data were more common at the urban site (17/22, 77.3%; 95% CI 56.6-89.9) than at the suburban site (10/22, 45.5%; 95% CI 26.9-65.3). Nine children (20.5%) had 2 complete wear days and 8 (18.2%) had 1. Overall, 77 of 91 wristbands distributed to children (84.6%; 95% CI 76.4-92.3) were returned (urban 38/44, 86.4%; suburban 39/47, 83%), and 32 of 44 children (72.7%; 95% CI 58.2-83.7) lost no wristbands (urban 17/22, 77.3%; suburban 15/22, 68.2%). Of the 14 lost bands, 8 were lost at the ECE and 6 at home. At the urban site, more bands were lost at home (4 vs 2), and at the suburban site, more were lost at the ECE (6 vs 2). Two suburban children chewed through an ECE band, and both bands were replaced. One returned child band had a water-damaged label and could not be analyzed.

**Table 1.** Characteristics of participating children by ECE setting.

| **Characteristic** | **Total N (%)** | **Urban ECE** | **Suburban ECE** |
|---|---|---|---|
| **Children age 3-5 years** |  |  |  |
| Enrolled, n (%) | 44 (100.0) | 22 (50.0) | 22 (50.0) |
| Sex, n (%) | 44 (100.0) | 22 (50.0) | 22 (50.0) |
| Female | 23 (52.3) | 12 (54.5) | 11 (50.0) |
| Male | 21 (47.7) | 10 (45.5) | 11 (50.0) |
| Race, n (%) | 41 | 21 | 20 |
| Caucasian | 15 (36.6) | 15 (71.4) | 0 (0.0) |
| Black | 23 (56.1) | 4 (19.0) | 19 (95.0) |
| Biracial or multiracial | 3 (7.3) | 2 (9.5) | 1 (5.0) |
| Primary language, n (%) |  |  |  |
| English | 42(95.5) | 22(100) | 20 (90.9) |
| Spanish | 2(4.5) | 0 (0.0) | 2 (9.1) |
| Household size, median (range) | 4 (2-12) | 3 (2-6) | 4 (2-12) |
| Caregiver education, n (%) | 38 | 20 | 18 |
| Primary school | 2 (5.3) | 0 (0.0) | 2 (11.1) |
| Secondary school | 1 (2.6) | 0 (0.0) | 1 (5.6) |
| HS diploma or some college | 11 (28.9) | 2 (10.0) | 9 (50.0) |
| College degree | 11 (28.9) | 7 (35.0) | 4 (22.2) |
| Postgraduate | 13 (34.2) | 11 (55.0) | 2 (11.1) |
| Health insurance, n (%) | 44 | 22 | 22 |
| Public | 19 (43.2) | 5 (22.7) | 14 (63.6) |
| Private | 24 (54.5) | 17 (77.3) | 7 (31.8) |
| None | 1 (2.3) | 0 (0.0) | 1 (4.5) |
| CHART asthma risk, n (%) | 42 | 22 | 20 |
| Low | 21 (50.0) | 9 (40.9) | 12 (60.0) |
| Moderate | 8 (19.0) | 4 (18.2) | 4 (20.0) |
| High | 13 (31.0) | 9 (40.9) | 4 (20.0) |
| Average nightly child sleep, n (%) | 44 | 22 | 22 |
| 12+ hours | 1 (2.3) | 1 (4.5) | 0 (0.0) |
| 10-12 hours | 21 (47.7) | 15 (68.2) | 6 (27.3) |
| 8-10 hours | 22 (50.0) | 6 (27.3) | 16 (72.7) |

Note. Abbreviations: CHART, CHILDhood Asthma Risk Tool; ECE, early childhood education.

**Table 2.** Feasibility indicators, overall and by ECE setting.

| **Indicator** | **Definition** | **Overall** | **Urban ECE** | **Suburban ECE** |
|---|---|---|---|---|
| Reach | Children aged 3–5 at the centers who consented | 46/189 (24.3) [18.8–30.9] | 23/120 (19.2) [13.1–27.1] | 23/69 (33.3) [23.4–45.1] |
| Began protocol | Consented children who began day 1 | 44/46 (95.7) [85.5–98.8] | 22/23 (95.7) [79.0–99.2] | 22/23 (95.7) [79.0–99.2] |
| All protocol components | Wristband, spot urine and caregiver questionnaire | 40/44 (90.9) [78.8–96.4] | 18/22 (81.8) [61.5–92.7] | 22/22 (100.0) [85.1–100.0] |
| Complete wear days: 3 | Children with 3 complete wear days | 27/44 (61.4) [46.6–74.3] | 17/22 (77.3) [56.6–89.9] | 10/22 (45.5) [26.9–65.3] |
| Complete wear days: 2 | Children with 2 complete wear days | 9/44 (20.5) [11.2–34.5] | 5/22 (22.7) [10.1–43.4] | 4/22 (18.2) [7.3–38.5] |
| Complete wear days: 1 | Children with 1 complete wear day | 8/44 (18.2) [9.5–32.0] | 0/22 (0.0) [0.0–14.9] | 8/22 (36.4) [19.7–57.0] |
| No band lost | Children who lost no wristband | 32/44 (72.7) [58.2–83.7] | 17/22 (77.3) [56.6–89.9] | 15/22 (68.2) [47.3–83.6] |
| Bands returned | Bands returned / bands given | 77/91 (84.6) [76.4–92.3] | 38/44 (86.4) [75.0–95.5] | 39/47 (83.0) [70.5–93.8] |
| ECE band lost | ECE bands lost / ECE bands given | 8/46 (17.4) [9.1–30.7] | 2/22 (9.1) [2.5–27.8] | 6/24 (25.0) [12.0–44.9] |
| Home band lost | Home bands lost / home bands given | 6/45 (13.3) [6.3–26.2] | 4/22 (18.2) [7.3–38.5] | 2/23 (8.7) [2.4–26.8] |
| Returned with intact label | Bands returned with a readable label / bands given | 76/91 (83.5) [74.2–91.4] | 38/44 (86.4) [75.0–95.5] | 38/47 (80.9) [66.0–92.2] |
| Spot urine | Children who gave a spot urine sample | 41/44 (93.2) [81.8–97.7] | 19/22 (86.4) [66.7–95.3] | 22/22 (100.0) [85.1–100.0] |
| Home Environment Questionnaire | Caregivers who completed it | 43/44 (97.7) [88.2–99.6] | – | – |
| ECE Facility Questionnaire | Enrolled staff who completed it | 9/9 (100.0) [70.1–100.0] | 4/4 (100.0) [51.0–100.0] | 5/5 (100.0) [56.6–100.0] |
| Feasibility Questionnaire: caregivers | Children whose caregiver completed it | 42/44 (95.5) [84.9–98.7] | 22/22 (100.0) [85.1–100.0] | 20/22 (90.9) [72.2–97.5] |
| Feasibility Questionnaire: staff | Enrolled staff who completed it | 8/9 (88.9) [56.5–98.0] | 4/4 (100.0) [51.0–100.0] | 4/5 (80.0) [37.6–96.4] |
| Staff wore wristbands | Enrolled staff who wore wristbands | 7/9 (77.8) [45.3–93.7] | 3/4 (75.0) [30.1–95.4] | 4/5 (80.0) [37.6–96.4] |
| Staff band analyzed | Staff who wore bands with ≥1 band analyzed | 4/7 (57.1) [25.0–84.2] | 2/3 (66.7) [20.8–93.9] | 2/4 (50.0) [15.0–85.0] |
| IAQ classrooms | Monitored classrooms that returned usable data | 4/4 (100.0) [51.0–100.0] | 2/2 (100.0) [34.2–100.0] | 2/2 (100.0) [34.2–100.0] |
| IAQ calendar days deployed | Installation to removal | – | 14 (May 12–25) | 28 (Mar 16–Apr 12); no readings Mar 31–Apr 10 |
| IAQ school days with data | Weekdays with readings 7 am–5 pm | 21 | 9 | 12 |
| IAQ school-hour readings received | Readings received / expected at each monitor's logging interval, mean of classrooms | 69% | 99% (Urban 1 100%, Urban 2 98%) | 39% (Suburban 1 37%, Suburban 2 40%) |

Values are n/N (%) with the 95% CI in brackets. Rates for children use the 44 children who began the protocol. CIs are Wilson score intervals; for band-level rates, CIs come from a bootstrap over children (2,000 replicates). Two chewed ECE bands were replaced. The Home Environment Questionnaire was not recorded by site. Abbreviations: CI, confidence interval; ECE, early childhood education; IAQ, indoor air quality.

**Figure 1.**
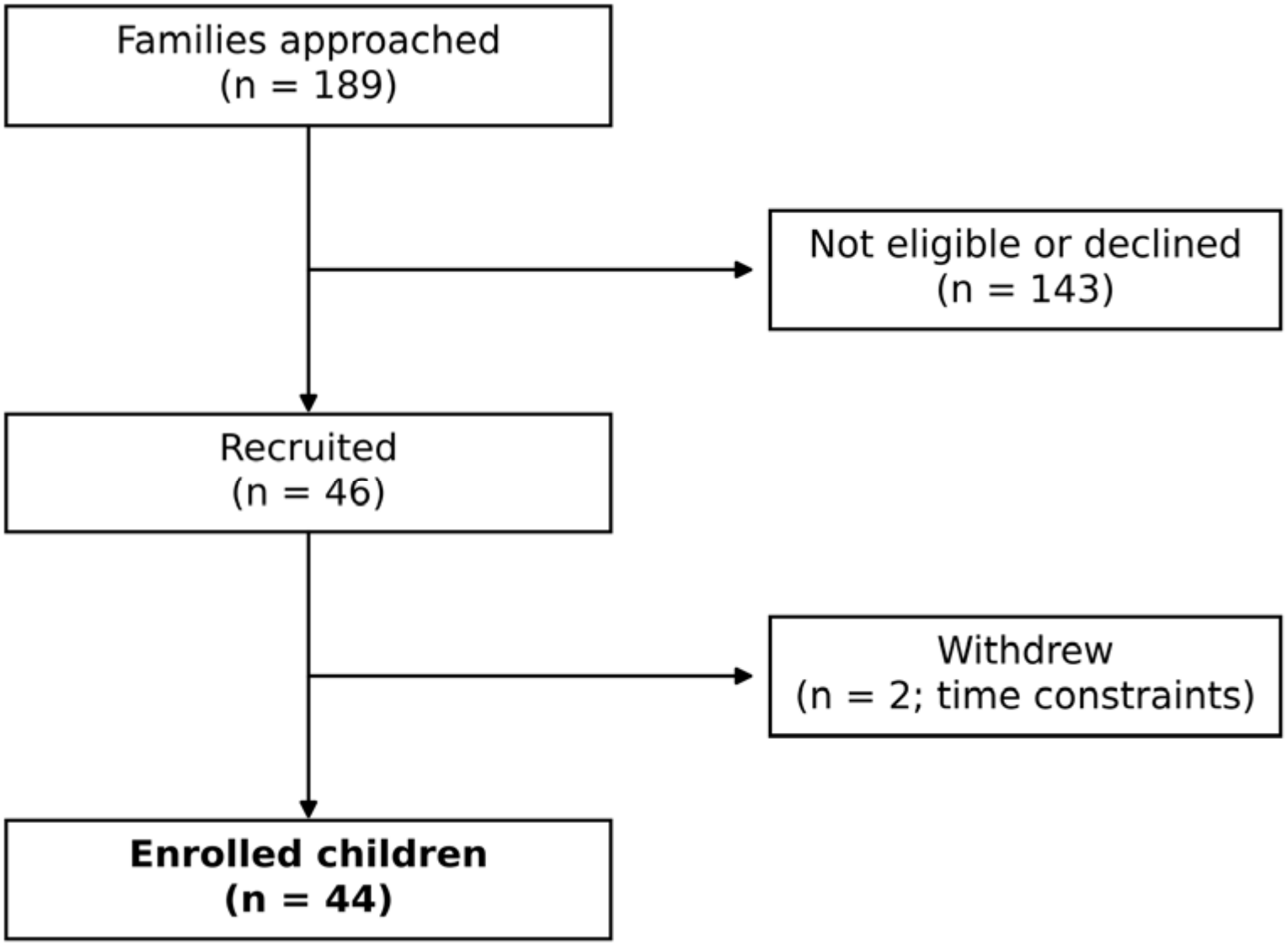
Flow of participant recruitment and enrollment across two early childhood education centers.

Forty-one children (93.2%, 41/44; 95% CI 81.8-97.7) provided a spot urine sample. All four monitored classrooms (100%) returned usable environmental monitoring data. IAQ monitors were deployed for 14 calendar days at the urban site and 28 at the suburban site, where monitoring was interrupted from March 31 to April 10, giving 9 and 12 school days with data. The urban monitors logged 99% of the expected school-hour readings and the suburban monitors 39%. Both suburban monitors recorded on every school day but shared repeated gaps of 10 minutes to 2 hours, so 36% of 15-minute school-hour periods had no reading from either monitor. The suburban summaries therefore rest on fewer readings, spread across every school day. The protocol called for at least 14 consecutive days of monitoring per site.^20^

Survey completion is summarized in Table 2. Ninety-eight percent of caregivers (43/44) completed the home environment questionnaire, and all 9 enrolled ECE staff (100%) completed the facility questionnaire. Among the 47 feasibility survey respondents (39 caregivers and 8 staff; Table 3), 77% reported the wristbands stayed on without difficulty, 87% agreed the wristbands did not interfere with learning or play, 68% reported children were eager to participate, and 77% expressed willingness to participate in future research. Seven of the 9 enrolled ECE staff (77.8%) wore wristbands voluntarily, and 4 of the 7 had at least one band analyzed. Five staff bands had water-damaged labels and could not be analyzed.

**Table 3.**
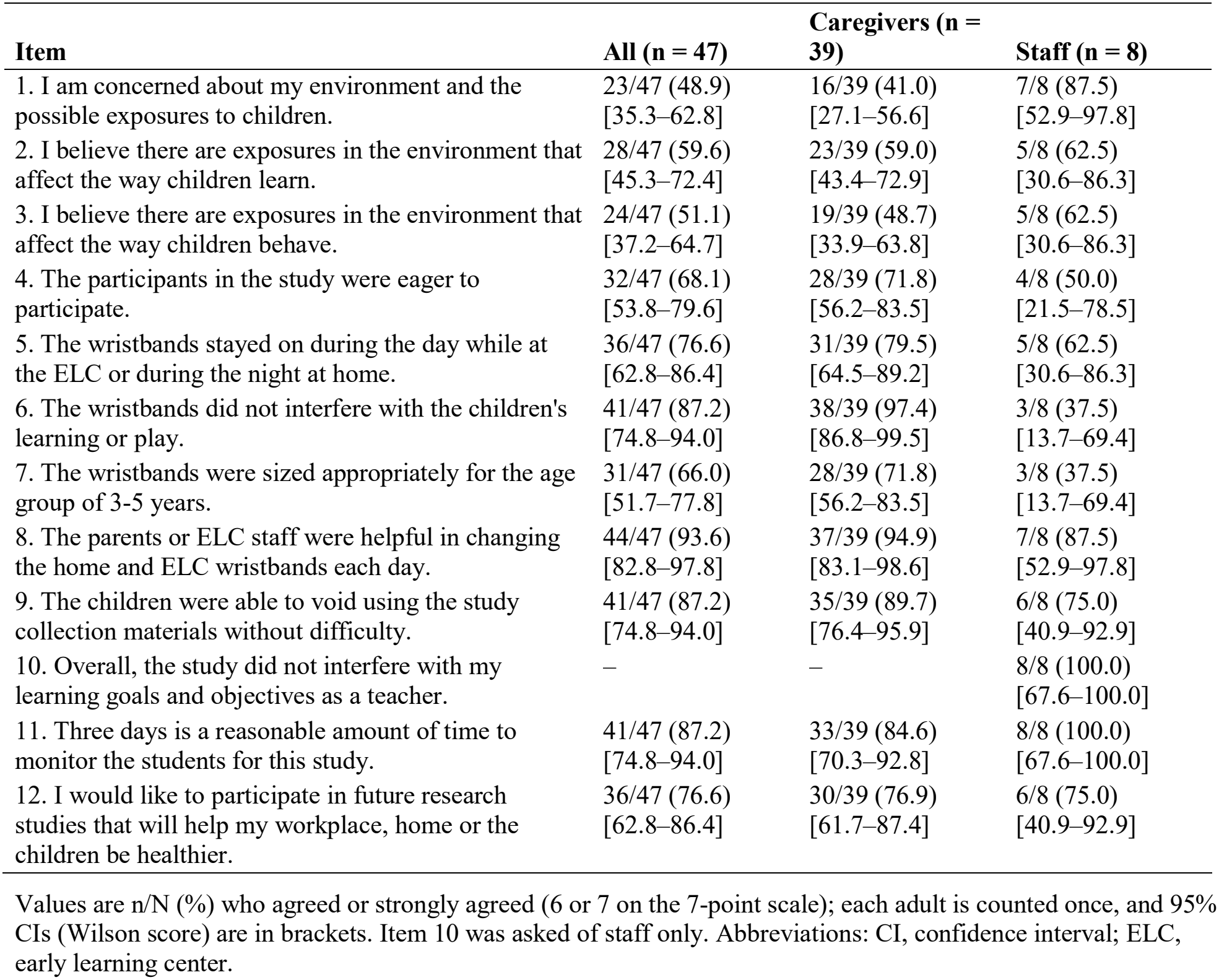
Feasibility questionnaire: caregivers and staff who agreed or strongly agreed.

IAQ monitoring showed considerable variability across the school day (Figures 2 and 3). Values are for weekday school hours (7:00 am to 5:00 pm) unless noted. CO_2_ averaged 821 ppm (range 400-2,029 ppm; urban 836 ppm, suburban 807 ppm), with 32% of readings at or above 1,000 ppm, the AirThings reference “high” level.^1,25,26^ TVOC averaged 285.0 ppb (range 46-2,952 ppb) and peaked at midday, coinciding with periods of highest classroom occupancy. PM_2.5_ averaged 13.1 µg/m^3^ (range 1-73 µg/m^3^), above the World Health Organization annual guideline (5 µg/m^3^) and the EPA annual standard (9 µg/m^3^), although these benchmarks apply to longer averaging periods^1^. CO2 and TVOC were lower outside school hours, and PM2.5 was lowest during weekends (mean 3.8 µg/m^3^). Of CO2 readings, 12% reached 1,000ppm on weekday nights and none did during the weekends. School-hour air varied more from day to day within a classroom than between classrooms (share of variance between classrooms: 0.05 for CO2, 0.17 for PM2.5, and 0.01 for TVOC; Table 4).

**Table 4.** Variation in school-hour classroom air between classrooms and from day to day.

| **Pollutant** | **Between classrooms (CV)** | **Day to day within a classroom (CV)** | **Share of variance between classrooms (95% CI)** |
|---|---|---|---|
| CO2 (ppm) | 6% | 25% | 0.05 (0.00–0.31) |
| PM2.5 (µg/m<sup>3</sup>) | 26% | 63% | 0.17 (0.00–0.48) |
| TVOC (ppb) | 6% | 71% | 0.01 (0.00–0.22) |

Daily school-hour means (weekdays 7 am to 5 pm; 42 classroom-days in four classrooms) with a random classroom intercept on the log scale; 95% CI by parametric bootstrap. With four classrooms these are rough planning values, and site cannot be separated from season (suburban site monitored in March to April, urban site in May). Abbreviations: CI, confidence interval; CV, coefficient of variation; TVOC, total volatile organic compounds.

**Figure 2.**
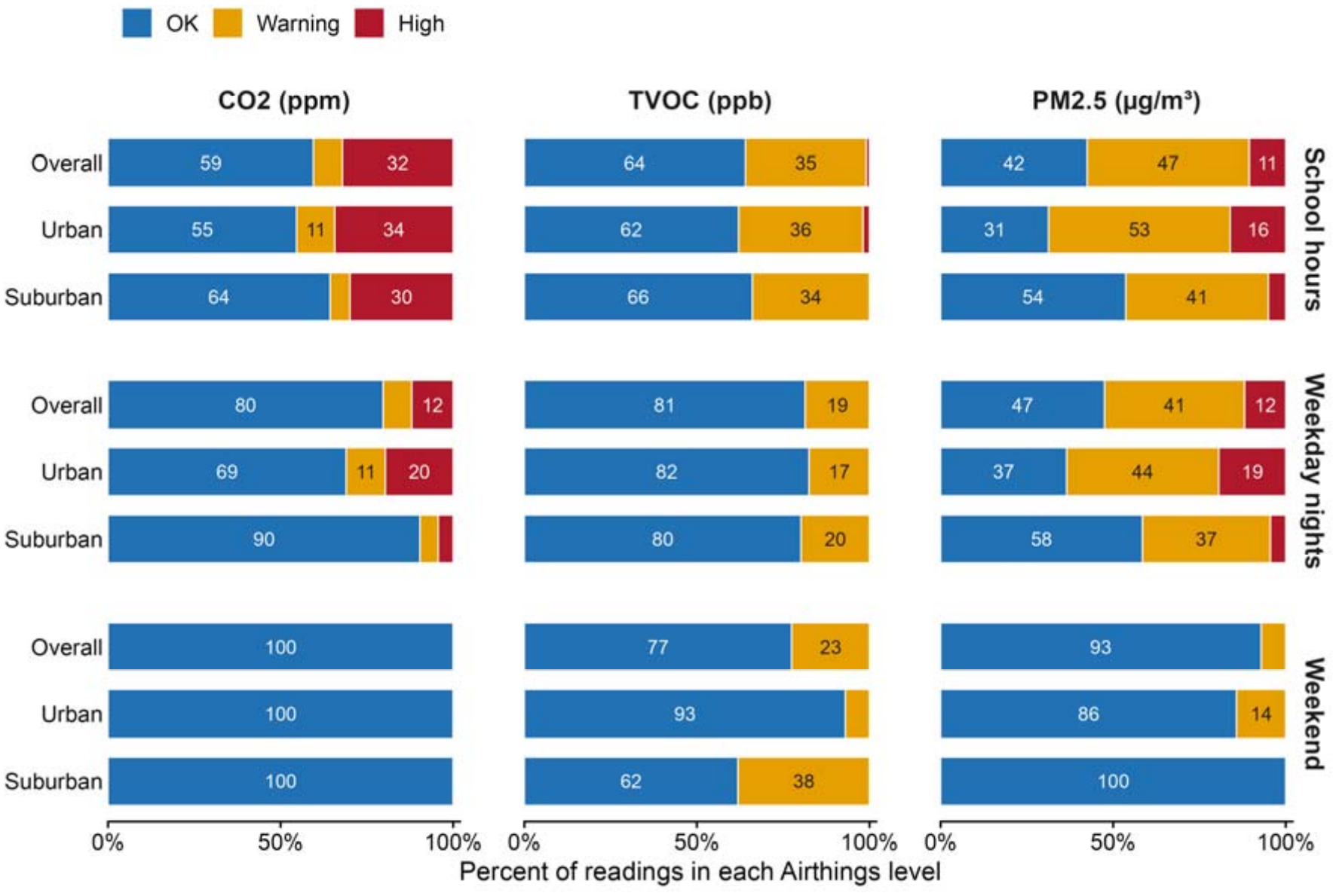
Classroom air by time of week. Share of readings in each Airthings reference level for CO2, TVOC and PM2.5, overall and by site, during weekday school hours (7 am to 5 pm), weekday nights and weekends, with classrooms weighted equally. Levels (OK / warning / high): CO2 <800 / 800-999 / ≥1,000 ppm; TVOC <250 / 250-1,999 / ≥2,000 ppb; PM2.5 <10 / 10-24 / ≥25 µg/m^3^. Numbers in the bars are percentages, shown when 9% or more.

**Figure 3.**
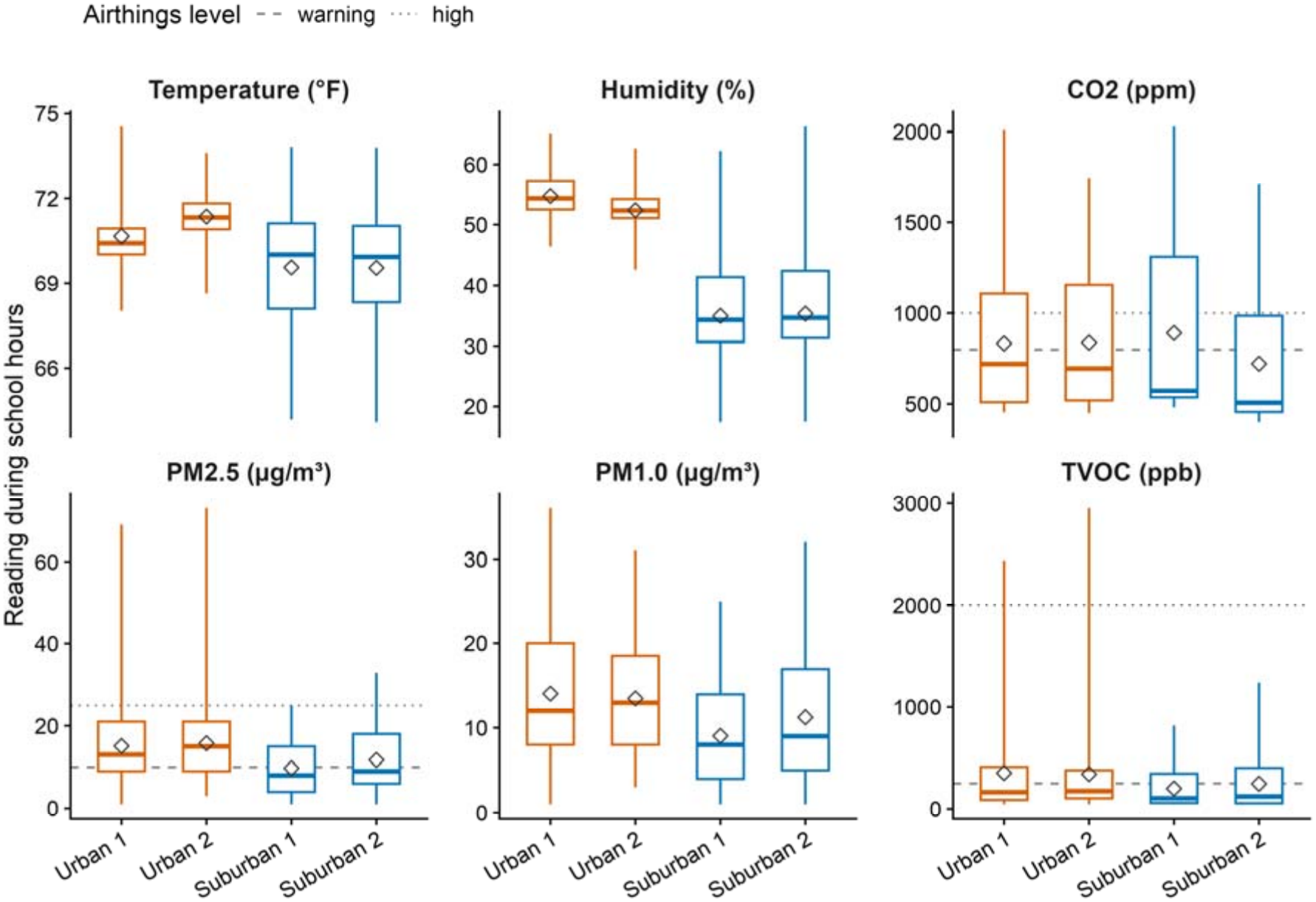
School-hour air by classroom. Box, median and interquartile range; whiskers, full range; hollow diamond, mean. Weekdays 7 am to 5 pm, every logged reading (180 to 2,125 readings per classroom and measure). Grey lines mark the Airthings warning (dashed) and high (dotted) levels for CO2, TVOC and PM2.5.

## Discussion

This pilot demonstrates that a multi-measure protocol combining silicone wristbands, urine biomonitoring, classroom IAQ monitoring, and caregiver and staff surveys is feasible and acceptable in real-world ECE settings. By pairing personal exposure wristband sampling in two microenvironments with concurrent classroom monitoring, the protocol extends prior work of young children that relied on single exposure metrics.^7-9,12^ A high completion rate (90.9%) of the 3-day protocol from the enrolled children coupled with survey agreement of protocol ease and wristband tolerability (77-87%) and no classroom disruption to learning (87%), suggests this protocol can be implemented into a classroom environment without disruption to ECE staff or overburdening the family.

Although both sites varied geographically with different sociodemographic characteristics, enrollment and withdrawal were similar across both sites. Several operational lessons emerged that will inform the design and implementation procedures in a larger follow up study. The gap between urine collection (93.2%) and full wristband return (72.7%) suggests that wristband retention, both at home and the ECE setting, may benefit from additional caregiver reminders or simplified exchange instructions. For example, at the suburban site the ECE director served as an on-site study liaison, sending frequent reminders via email, phone call and text messages to caregivers about returning study items and following up on pending items with the research team. Reminders were also sent out at the urban site but were less frequent and less personalized to direct participants and caregivers. Supporting and establishing an onsite liaison and standardized reminder system may improve overall consistency in a larger scaled study. The classroom monitoring window, while feasible, generated substantial data volume. However, two full weekends plus overnight monitoring seems valuable to capture in order to compare IAQ when children are present versus when children are not in the building.

This pilot has several limitations. The sample size (44 children who began the protocol, of 46 consented) with the inclusion of one urban and one suburban setting limits generalizability. The two sites were also monitored in different months (March and May), so site differences in IAQ cannot be separated from season. Our results may not apply to other centers, children, or regions of the country. The pilot study was built to test feasibility, not to compare groups and understand differences. A sample this small cannot reliably detect differences or estimate effect sizes in preschool children, but it does provide planning numbers for a larger study: completion and loss rates with confidence intervals, and how much classroom air varies between classrooms and from day to day. It also establishes research foundations and provides contextual structure with data to support study procedures, feasible study instruments, and realistic study parameters for young children. ECE staff participation in wristband sampling was voluntary and was likely not needed. While it provided firsthand experiential data on wristband wear and feasibility, it may have introduced selection bias toward more health-conscious or engaged staff. The 3-day monitoring window, while practical, captures a narrow fingerprint of children’s cumulative exposures. Protocol fidelity was assessed over 3 continuous days, and adherence to daily wristband exchanges may decline over longer monitoring periods. Wristband integrity was also a challenge. Several children’s wristbands broke and had to be replaced during the monitoring period, which may have interrupted the overall measure of continuity. Sizing issues and bands slipping off led a few children to wear their wristbands on the ankle rather than the wrist, so exposure estimates may not be directly comparable across placement sites. The agreements discussed here should be monitored prospectively in longer-term studies to assess whether it remains feasible over longer monitoring periods. Despite limitations, this pilot provides proof of concept and supports the feasibility of a multi-measure approach to assess preschool ECE exposures that may contribute to child health. It lays critical groundwork for future work to adequately power a study to evaluate ECE IAQ, chemical exposures, and early child health.

## Conclusions

ECE centers can serve as vital community partners in pediatric environmental health research. Over our 3-day protocol period, there was high retention and completion among 3- to 5-year-old children at each respective study site with support from ECE community members. These findings will inform the design of future work in a larger study testing indoor air interventions and pediatric respiratory outcomes in ECEs.

## Data Availability

The datasets generated during this pilot study are available from the corresponding author upon request.

## Declarations

This study was approved by the Emory University Institutional Review Board (IRB00112664). Written informed consent was obtained from a parent or legal guardian for each participating child, and verbal assent was obtained from each child. All ECE staff participants provided individual informed consent.

## Consent for publication

N/A

## Authors’ contributions

RRP-Formal analysis, validation, visualization, resources, and writing-original draft, review, and editing; LB-Project administration, methodology, investigation, data curation, validation, writing-review and editing; YP-Formal analysis, validation, visualization, writing-review and editing; AA-resources, validation, writing-review and editing; LM-Conceptualization, methodology, funding acquisition, supervision, writing-review and editing, AF-Conceptualization, methodology, writing-review and editing; AM-Conceptualization, methodology, investigation, formal analysis, visualization, supervision, writing-original draft, review and editing

## Acknowledgements

We would like to thank all the patients and families who have participated in this study. We would also like to thank our collaborators at the Sheltering Arms study sites. This time and willingness to participate in children’s health research make this possible.

## Footnotes

1 25-26

